# Reference-relative changes in human bladder transcriptomes after relief of benign prostatic obstruction and cross-species testing of a pig-derived signature

**DOI:** 10.64898/2026.12.23.26371410

**Authors:** Jingming Yang, Duo Zhao, Lan Wang, Qibo Fu

**Affiliations:** Department of Urology, Huai’an Hospital of Traditional Chinese Medicine, Huai’an, Jiangsu, China; Department of Orthopedics, The First People’s Hospital of Guannan County, Lianyungang, Jiangsu, China; Department of Obstetrics and Gynecology, Huai’an 82 hospital, Huai’an, Jiangsu, China; Department of Urology, Jiading District Central Hospital Affiliated Shanghai University of Medicine & Health Sciences, Shanghai, China

**Keywords:** benign prostatic obstruction, bladder remodeling, transurethral resection of the prostate, comparative transcriptomics, gene expression signatures, orthologs

## Abstract

We examined whether human bladder transcriptomes shifted toward a historical reference after surgery for benign prostatic obstruction and whether a pig-derived gene expression signature captured this response. We reanalyzed public transcriptomic data from six men without detrusor overactivity who underwent bladder biopsies before and three months after transurethral resection of the prostate. Reference distance was the mean absolute standardized deviation in expression across 25,806 genes relative to six bladder samples from a separate study. By comparing bladder dome samples from four pigs with partial obstruction and five nonsurgical controls, we selected 100 upregulated and 100 downregulated genes from 8,102 orthologs shared by humans, pigs and rats. We used within-sample expression ranks to score the fixed signature in these men and 26 rats. Reference distance decreased in all six men (mean paired change −0.3436, descriptive 95% confidence interval −0.5393 to −0.1480, unadjusted two-sided exact *P* = 0.03125). Post hoc Holm adjustment across the human distance and signature tests yielded *P* = 0.0625 for distance. All four protein-coding sensitivity analyses showed decreases in every patient (Holm-adjusted *P* = 0.125 each). Pseudogenes accounted for 178 of 194 genes (91.75%) in the study-defined Persistent category. In the primary human transfer test, signature scores fell in four men and rose in two (mean paired change −0.0170, descriptive 95% confidence interval −0.0585 to 0.0245, two-sided exact *P* = 0.34375). In exploratory comparisons of independent rat groups, the mean score was higher after six weeks of obstruction than after sham surgery (+0.1337) and lower 10 days after relief than after six weeks of obstruction (−0.0880, two-sided Holm-adjusted *P* = 0.000666 for both). Human bladder transcriptomes consistently moved closer to the historical reference. Whether the pig-derived signature tracks the human response to surgery remains uncertain.

## Introduction

Benign prostatic obstruction (BPO) is a common cause of bladder outlet obstruction (BOO) in men. Sustained loading of the bladder wall can lead to detrusor hypertrophy, collagen deposition and changes in the urothelium ^[1,2]^. Transurethral resection of the prostate (TURP) generally improves urinary flow and reduces postvoid residual volume ^[3–5]^. Storage symptoms can persist after surgery, and a systematic review found no reliable preoperative predictor of their persistence ^[6]^.Less is known about how extensively the molecular changes in the bladder wall resolve after surgery.

Human studies have linked bladder gene expression to urodynamic patterns of dysfunction ^[7]^. Urothelial proteomic profiles also differed between men with and without overactive bladder at the time of TURP ^[8]^. Paired biopsies allow investigators to follow these molecular changes within individual patients.

Akshay et al. analyzed bladder dome biopsies from six men before and three months after TURP ^[3]^. In a principal component analysis of a 22-gene panel, postoperative samples clustered closer to controls. The panel included genes selected for differences between pressure groups or for changes after surgery in the high-pressure group. Whether this pattern extends to the broader transcriptome of each patient remains unclear.

Animal models offer a way to ask whether genes that respond to experimental obstruction also change after surgical relief in patients. Sampling site matters because the same genes can respond in opposite directions in the porcine bladder dome and trigone ^[9]^. In rats, some molecular changes persist after de-obstruction ^[10,11]^. Bigger-Allen et al. integrated transcriptomic and proteomic data to identify candidate markers of obstruction and examine their responses to treatment ^[12]^. A complementary test is to define a signature in one species and evaluate it unchanged in others. We first measured within-patient changes in transcriptomic distance to six historical reference samples from a separate study ^[7]^. We assessed sensitivity to reference composition, gene biotype and expression processing, and classified genes by their patterns of deviation across visits.

We then derived a signature from porcine bladder dome samples to match the human biopsy site. Our primary transfer test asked whether the signature score decreased after TURP in the same six men. Comparisons across independent rat groups were exploratory.

## Materials and methods

### Study design and data sources

In this secondary analysis, we first assessed changes in human bladder transcriptomes relative to a historical reference. We then derived an obstruction signature in pigs and tested it in the same six men and in separate groups of rats (Table 1). The primary transfer test was the paired human comparison (H1). Both rat comparisons (H2 and H3) were exploratory. Sample sizes reflected the available public data.

**Table 1.**
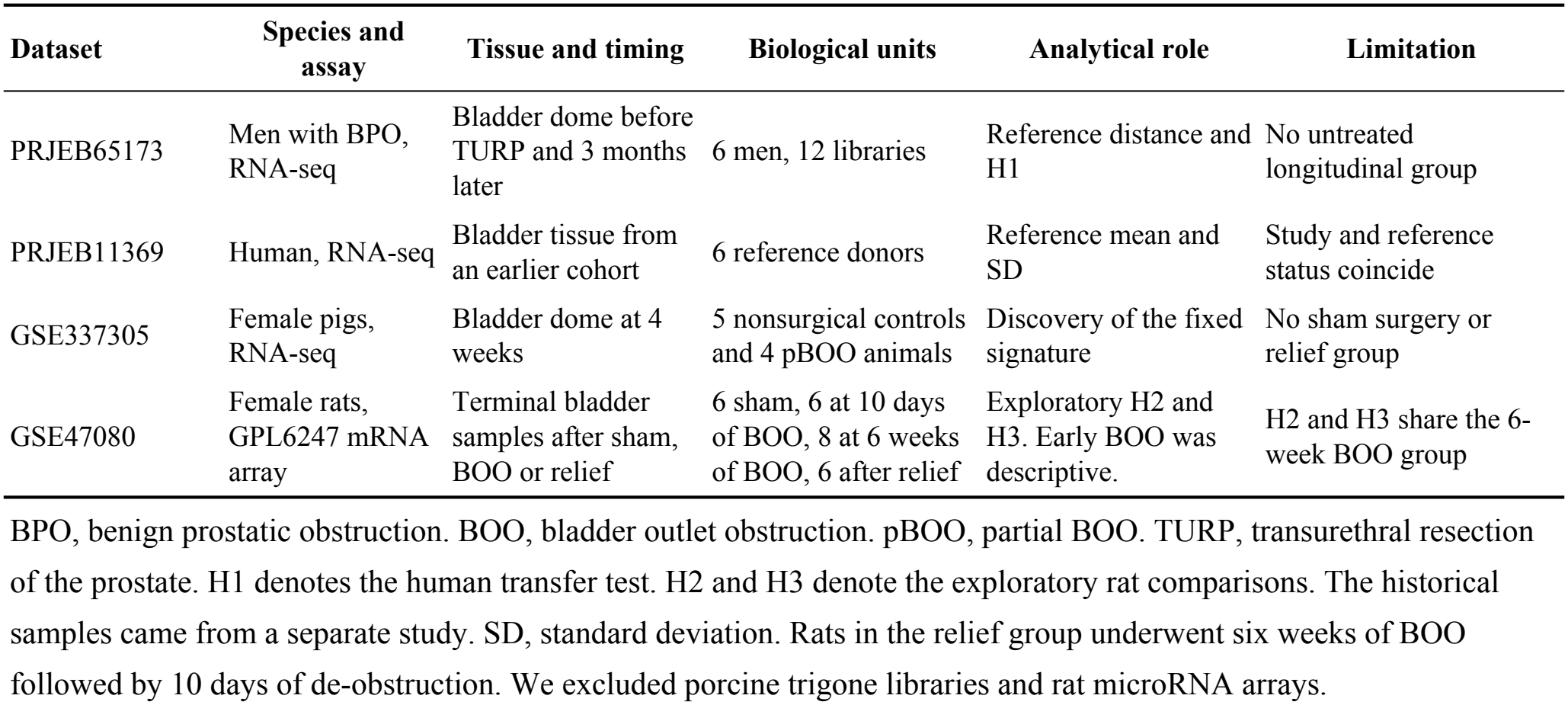
Study datasets, sample structures, and analytical roles.

European Nucleotide Archive (ENA) study PRJEB65173 provided paired RNA sequencing (RNA-seq) data from six men with BPO and no detrusor overactivity ^[3,13]^. Bladder dome biopsies collected before and three months after TURP contained detrusor muscle and overlying urothelium. Three men had high and three had medium detrusor pressure at maximum flow (≥90 and <90 cm H₂O, respectively). We analyzed all six pairs together.

We paired samples using patient identifiers embedded in ENA sample titles. The records distinguished sampling occasions but did not explicitly identify their timing relative to TURP. Initial assignments used sample names, study design and the observation that samples labeled T2 were closer to the historical reference than those labeled T1. We subsequently verified all 12 assignments against the sample labels and legend on page 30 of a presentation by Burkhard ^[14]^. None required revision (S1 Table).

Six bladder samples from PRJEB11369 served as the historical reference ^[7]^. Most donors underwent cystoscopy for stone treatment and met the source study’s symptom and voiding criteria. Reference status coincided with study of origin. No untreated longitudinal comparison group was available. Gene Expression Omnibus (GEO) series GSE337305 included nine adult female mini-swine ^[9,15]^. Five served as nonsurgical controls and four underwent partial bladder outlet obstruction (pBOO) for four weeks. We selected one dome library per animal to match the human biopsy site and excluded trigone libraries.

We included 26 GPL6247 bladder mRNA arrays from female Sprague–Dawley rats in GSE47080 and excluded microRNA arrays ^[10,11]^. GEO sample titles identified four terminal groups comprising sham surgery (n = 6), 10 days of BOO (n = 6), six weeks of BOO (n = 8) and 10 days of de-obstruction after six weeks of BOO (n = 6). We treated each array as one animal.

### Human RNA-seq processing and reference distance

Both human studies reported 100-bp single-end sequencing ^[3,7]^. We realigned reads to the GRCh38 primary assembly with Rsubread and used featureCounts to count exon-overlapping reads by gene with Ensembl release 110 annotation ^[16,17]^. We counted uniquely mapped primary reads without strand restriction, excluding reads assigned to multiple genes. The 25,806 retained genes had at least 10 counts in each of at least two libraries, which also satisfied the initial 10-count total threshold.

We estimated median-of-ratios size factors jointly for all 18 libraries in DESeq2 ^[18]^ and applied a blind variance-stabilizing transformation (VST) under an intercept-only model. Study and reference status were inseparable, so the model omitted a study term. Systematic study differences could contribute to the measured distances.

For each gene *g*, we estimated the mean *μ_g_* and sample standard deviation (SD) *σ_g_* across the six reference samples. To limit the influence of small SDs, we used the larger of 0.25 VST units and the 10th percentile of positive reference SDs as a common floor (*f* = 0.25). For transformed expression *V_gs_* in sample *s*, we defined the signed deviation *z_gs_* and distance *D_s_* across *G* = 25,806 genes as

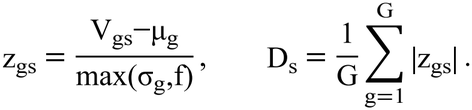

The primary distance outcome was the mean of the six paired changes ΔD_i_ = D_i,post_−D_i,pre_. A negative value indicates a smaller distance to the historical reference after TURP.

We omitted each historical reference sample in turn and recalculated reference statistics while holding the joint VST matrix fixed. We evaluated three alternative distances alongside *D_s_*. These were the root mean square of *z_gs_*, the mean absolute standardized deviation after replacing the VST reference mean with the median while retaining the regularized SD, and the mean absolute standardized deviation of log₂(normalized counts + 1) from the corresponding reference mean. We performed principal component analysis (PCA) on the 2,000 most variable VST genes (S1 Fig and S2 Table).

### Statistical analysis

Patients and animals were the units of inference. For paired human tests, we calculated the unstudentized mean change (postoperative minus preoperative) under all 2⁶ = 64 sign assignments. For independent animal groups, we calculated the difference in means under all allocations preserving group sizes. Exactness requires invariance under independent sign changes of the paired differences or exchangeability of animal group labels under the respective null hypothesis ^[19]^.

The two-sided exact *P* value was the proportion of assignments with an absolute statistic at least as large as observed. We included the observed assignment and all ties. We used paired *t* and Welch *t* distributions for descriptive 95% confidence intervals (CIs) for human and rat contrasts, respectively. We used a significance level of 0.05 unless otherwise specified.

The all-gene distance test was the primary test in the initial human analysis and was evaluated without adjustment. Because H1 used the same patients, we also applied Holm adjustment ^[20]^ across these two human tests as a post hoc sensitivity analysis (S2 Table).

### Operational classification of gene fates

We defined a reference-compatibility band with half-width 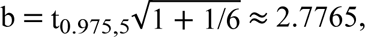 based on the nominal 95% prediction interval for one new observation under normal sampling. Given SD regularization and differences between studies, we used the band only as a classification rule.

At each time point, we classified a gene as deviated if at least four of six patients had *z* > *b* or at least four had *z* < −*b*, reference-compatible if at least five had |*z*| ≤ *b*, and uncertain otherwise. For each gene and patient, we calculated

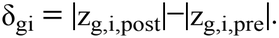

A coherent decrease required δ_gi_ ≤ −0.5 in at least four patients and a mean change of −0.5 or less. A coherent increase required δ_gi_ ≥ 0.5 in at least four patients and a mean change of 0.5 or more.

We assigned six candidate labels. Reversed indicated a transition from deviated to reference-compatible with a coherent decrease. Resolving required deviation in the same direction at both time points with a coherent decrease. Persistent included all other genes deviated at both time points, including those that changed direction. Stable indicated compatibility at both time points. Emergent indicated a transition from compatible to deviated with a coherent increase. All remaining patterns were Indeterminate.

We retained all genes but assigned Indeterminate if any of five flags applied. These were an uncertain state at either time point, a transition lacking the required coherent change, counts ≥10 in fewer than two reference libraries, agreement with the original candidate label in fewer than five of six reference omissions, or a different candidate label after median centering (S3 and S4 Tables).

We examined candidate labels before quality filtering across nine combinations of band multipliers (0.85, 1.00, 1.15) and change thresholds (0.25, 0.50, 0.75). After omitting each patient pair, we kept the reference and band fixed, required four of five patients for deviation or coherent change and five of five for compatibility, and retained the mean-change criterion. We compared candidate labels without modifying final assignments.

### Protein-coding sensitivity analyses

We grouped Ensembl 110 biotypes into protein-coding (PC), pseudogene, long noncoding RNA-related and other categories. Three post hoc analyses restricted the original standardized deviations to all PC genes (16,255), detectable PC genes (14,639) and detectable PC genes without SD regularization (7,641). Detectability required counts ≥10 in at least three of 12 BPO libraries and at least two of six reference libraries. A fourth analysis refitted the blind VST to PC counts across all 18 libraries and recomputed distances with *f* = 0.25.

We applied Holm adjustment across the four two-sided sign-flip tests ^[20]^. We omitted each patient pair in turn for all five distance specifications and repeated reference deletion for the PC refit (S2 Fig and S2 Table). Subsetting preserved the original gene labels. We assessed detection, SD regularization, paired changes and label stability for all 14 PC genes classified as Persistent (S5 Table). S3 Fig summarizes the classification and its sensitivity to the thresholds.

### Biological processes and operational equivalence

We constructed 4,475 Gene Ontology biological process (GO-BP) sets of 15–250 eligible genes using uniquely mapped human annotations from org.Hs.eg.db (GOALL and ONTOLOGYALL) and GO.db. Sample scores were the mean |*z*| across member genes ^[21]^. We calculated each patient’s postoperative change in score. To assess specificity, we subtracted the corresponding change among nonmembers in the 19,636-gene annotated background from the change within the set. We tested both contrasts using two-sided paired *t* and exact sign-flip tests, applying Benjamini–Hochberg (BH) adjustment separately across 4,475 sets for each contrast and test type ^[22]^.

We estimated gene-specific reference means and SDs (SD floor, 0.25) using CTRL_C1, CTRL_C3 and CTRL_C5 and applied them to patients and the three remaining reference samples. For each set, we compared six postoperative and three held-out reference scores using two one-sided Welch tests (TOST) ^[23]^. We used the larger one-sided *P* value and applied BH adjustment across sets. Nominal equivalence required the 90% Welch interval for the mean difference to fall entirely within ±0.50 mean |*z*| units. We examined preoperative equivalence separately.

We evaluated margins of ±0.25, ±0.50 and ±0.75 in this split and assessed ±0.50 across all 20 three-versus-three reference splits, adjusting across sets by BH within each specification. These exploratory margins have no established clinical interpretation (S6 Table).

### Analyses accounting for baseline selection

In the main split, excess deviation *E* was the patient mean minus the held-out reference mean. When preoperative excess was at least 0.50, we calculated the signed recovery index 1−E_post_/E_pre_. Negative values indicate increased excess, and values above one indicate a postoperative mean below the held-out mean.

To examine regression toward the mean after baseline selection ^[24]^, we repeated selection and classification under all 64 within-patient time-label assignments. We reported unadjusted upper-tail probabilities for gene counts, including ties. For each GO set, we evaluated decreases in excess and increases in the recovery index conditional on meeting the baseline threshold under each assignment. The denominator was the number of eligible assignments for that set. We applied BH adjustment separately for each measure across the 4,086 sets eligible under the observed labels. This approach cannot estimate untreated longitudinal change.

Thirteen of the 19 Emergent genes had GO annotations. We tested their overlap with seven themes defined by GO term names. From 8,720 GO-annotated genes compatible with the reference at baseline, we drew 4,999 comparison sets matched on baseline |*z*|, annotation degree and SD regularization. For each theme, the upper-tail *P* value was (k + 1)/5,000, where *k* was the number of draws with at least the observed overlap. We applied BH adjustment across themes separately for matched tests and one-sided Fisher tests (S4 Fig and S6 Table).

### Cross-species ortholog mapping and expression processing

Using stable identifiers from Ensembl Compara release 115 ^[25,26]^, we required one-to-one human–pig and human–rat orthology with confidence scores of 1 for both links. Genes had to be protein-coding in all three species and in human Ensembl release 110.

We matched the nine porcine dome libraries to the deposited integer count matrix using GEO and animal identifiers. The rat study reported robust multiarray analysis for summarization and normalization ^[10,11,27]^. We used the processed GPL6247 matrix and the official platform annotation. We retained main-category probe sets mapping unambiguously to an Entrez Gene ID and a single rat Ensembl 115 gene. Values ranged from 4.46 to 17,281.26 (median 207.24), consistent with a linear intensity scale. Because the export scale was uncertain, we applied log₂ before taking the median across probe sets per gene and array. We did not reprocess CEL files.

The shared set *U* comprised 8,102 triplets with counts ≥10 in at least three of 12 human BPO libraries and at least three of nine pig dome libraries, and finite, nonconstant expression across 26 rat arrays. These filters ignored within-cohort group labels. Given *U*, only the porcine comparison determined signature membership and direction (S7 and S8 Tables).

### Derivation and internal assessment of the porcine signature

We compared the four pBOO animals with the five nonsurgical controls in DESeq2 using condition as the sole predictor ^[18]^. We estimated median-of-ratios size factors over *U*, fitted a parametric dispersion trend and obtained unshrunk log₂ fold changes and signed Wald statistics. Sample diagnostics included PCA of the 500 genes with the highest variance in log₂-normalized expression and inspection of Cook’s distances. We included all nine animals and retained the default gene-level Cook’s distance filter. We disabled automatic count replacement and independent filtering.

BH adjustment used all 8,102 genes in the denominator, including 103 without testable *P* values. We tested against zero log₂ fold change and selected genes with BH-adjusted *P* (*q*) ≤ 0.10 and absolute estimated log₂ fold change ≥0.5. We required at least 50 qualifying genes per direction and retained at most 100. We ranked by signed Wald statistic, descending for upregulated and ascending for downregulated genes, breaking ties by human Ensembl ID. The first 100 per direction formed the fixed Up and Down sets (S9 Table).

We refitted the model after omitting each animal, keeping *U* and the signature fixed. We recorded convergence, testability, sign agreement, threshold retention and score contrasts among the remaining animals. This assessed stability conditional on selection (S5 Fig and S10 Table).

### Obstruction signature scoring and transfer tests

We used within-sample ranks to score the two directional gene sets ^[28]^. Within each sample, we ranked all genes in *U* in ascending order, assigning average ranks to ties. Inputs were raw porcine counts, size-factor-normalized human counts and rat gene-level expression. For expression *X_gs_* of gene *g* in sample *s*, the fractional rank *r_gs_* and obstruction signature score (OSS) were

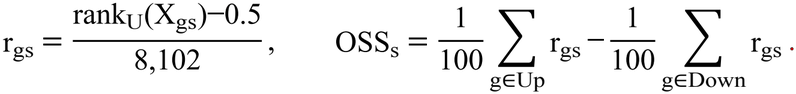

Higher scores indicate higher relative expression of the Up genes compared with the Down genes. Human OSS calculation did not use historical reference means or standard deviations.

H1 required a negative mean paired OSS change and a two-sided exact *P* ≤ 0.05. H2 compared six-week BOO with sham surgery. H3 compared de-obstruction with the same six-week group. The 10-day BOO group was descriptive. The original one-sided tests assessed higher OSS for H2 and lower OSS for H3. We could not verify that the directions had been specified before data inspection. We treated both comparisons as exploratory and added two-sided sensitivity tests after examining the data.

We enumerated 3,003 allocations per rat contrast and applied Holm adjustment across H2 and H3 separately for the original one-sided and exploratory two-sided tests at each processing scale. The original intersection–union rule required all three expected directions and all unadjusted *P* values ≤0.05. We report the maximum of the three original *P* values (two-sided H1 and one-sided H2 and H3) descriptively (S6 Fig and S11 Table).

For the scale sensitivity analysis, we took gene-level medians directly from the deposited rat values without the additional log₂ transformation. We held the probe map, *U* and the signature fixed. We compared scores across the two preprocessing methods for all 26 rats using Spearman correlation and the mean and maximum absolute differences. We then repeated both rat contrasts.

### Exploratory concordance and pathway analyses

For each gene, we calculated the difference in mean fractional rank between animal groups or the mean paired rank change in humans. We summarized Spearman correlations and sign agreement across *U* and within the signature. Sign agreement excluded nonfinite or zero changes in either contrast. We reversed relief effects only when aligning them with obstruction. We decomposed each patient’s OSS change into the mean fractional-rank change of Up genes minus the mean fractional-rank change of Down genes (S7 Fig and S12 Table).

We mapped Molecular Signatures Database (MSigDB) 2025.1.Hs Hallmark and Reactome sets by exact ^[29–31]^, case-sensitive matching to unique human Ensembl 115 symbols (7,687 of 8,102 genes). We retained 49 Hallmark and 740 Reactome sets of 15–250 genes. Each pathway score was the mean fractional rank of its members minus the mean across all other genes in *U*, including unmapped genes.

We tested porcine pBOO versus control, H2, H3 and human postoperative versus preoperative scores using two-sided exact tests over 126, 3,003, 3,003 and 64 assignments, respectively. We applied BH adjustment across all 3,156 tests. Because the rat contrasts shared the six-week BOO group, we treated comparisons of their directions as descriptive.

We separately assessed over-representation of the Up and Down sets using one-sided Fisher’s exact tests. The background comprised 7,591 symbol-mapped genes with testable porcine results, including 97 Up and 96 Down genes. We applied BH adjustment across all 1,578 tests. Both pathway analyses used a false discovery rate threshold of 0.05 (S8 and S9 Figs and S13 Table).

### Software and reproducibility

Analyses used R 4.4.2 and DESeq2 1.46.0. We plotted S1 Fig from exported PCA coordinates and paired distances using Python 3.12 and Matplotlib 3.10.8. The proteomic, single-nucleus and spatial transcriptomic resources in S14 Table (PXD044777, GSE270224 and GSE307744) provided context only. S15 Table summarizes analytical parameters, software versions and the contents of the reproducibility records.

### Ethics statement

The present secondary analysis of publicly available, de-identified data was exempt from additional institutional ethics review. We recruited no participants, collected no new specimens and performed no new animal procedures. The original human studies reported approval by the Ethics Committee of the Canton of Bern, Switzerland (KEK 146/05 and KEK 331/14), and written informed consent from all participants ^[3,7]^. The original animal studies are described in the source publications ^[9–11]^.

## Results

### Reference distance decreased in all six patients after TURP

The same six patients contributed to both human analyses (Fig 1A). Three months after TURP, all six had a lower transcriptomic distance to the historical reference than at baseline (Fig 1B). For the 25,806 eligible genes, the mean reference distance (D) fell from 1.4832 to 1.1396. The mean paired change was −0.3436 (descriptive 95% CI −0.5393 to −0.1480). Individual changes ranged from −0.5731 in P23 to −0.1192 in P25.

**Fig 1.**
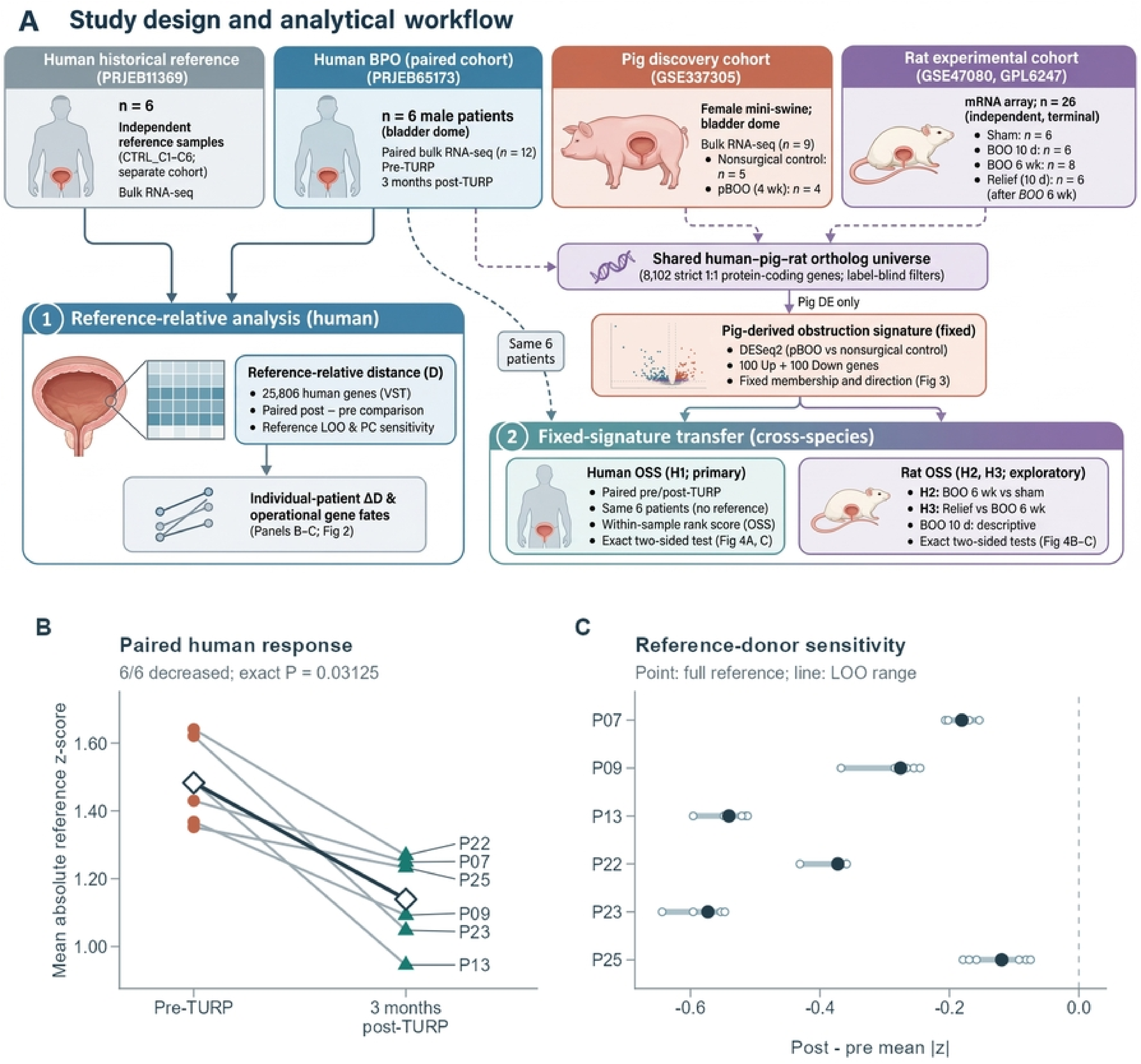
Study design and human bladder transcriptomic distance before and after TURP. (A) The same six men contributed paired biopsies to both human analyses. Six historical samples defined reference distance (*D*). Scoring the pig-derived signature required no historical reference. (B) Lines connect each patient’s mean absolute standardized deviations across 25,806 genes before and three months after transurethral resection of the prostate (TURP). Open diamonds indicate means. (C) Filled circles show paired changes in *D* using all reference samples. Open circles show estimates after each reference omission. Horizontal segments span the resulting ranges.

The unadjusted two-sided exact *P* value was 0.03125 (2 of 64 sign assignments). In a post hoc analysis treating the all-gene distance test and the subsequent human signature transfer test (H1) as one family, the Holm-adjusted *P* value for D was 0.0625 (S2 Table).

Each patient’s change remained negative when we omitted each of the six historical reference samples in turn (36 estimates in total, Fig 1C). The estimate closest to zero was −0.0745 for P25 when CTRL_C6 was omitted.

All three alternative distance measures decreased in all six patients. Mean changes were −0.5176 for the root mean square of mean-centered VST z scores, −0.3446 for mean |z| with median centering on the VST scale and −0.3530 for mean |z| based on log₂(normalized counts + 1) (S1 Fig and S2 Table).

### Protein-coding sensitivity analyses showed consistent decreases

Of the 25,806 genes, 16,255 were protein-coding (PC), 3,052 were pseudogenes, 5,703 were classified as long noncoding RNA-related and 796 belonged to other biotypes.

Mean paired changes were −0.4187 for all PC genes, −0.4135 for 14,639 detectable PC genes and −0.4846 for the 7,641 detectable PC genes whose reference SDs did not require regularization. Refitting the blind VST using PC genes alone yielded a mean change of −0.4054 (Fig 2A).

**Fig 2.**
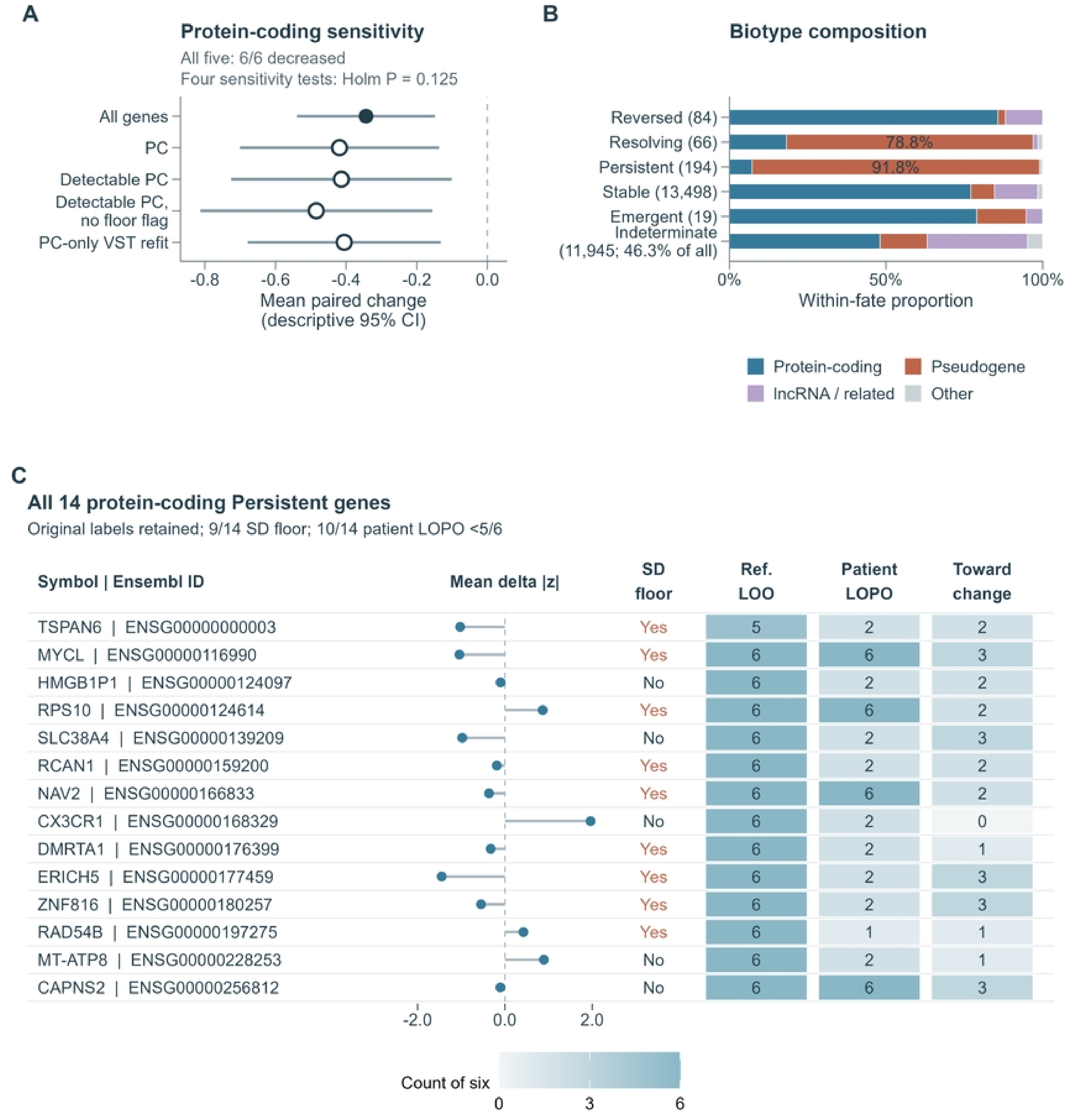
Protein-coding sensitivity analyses and gene biotypes across fate categories. (A) Mean paired changes in reference distance for all genes (filled circle) and four protein-coding analyses (open circles). Horizontal lines show descriptive paired *t* 95% confidence intervals. (B) Biotype proportions within each final category, with total counts in parentheses. (C) For each protein-coding Persistent gene, the matrix shows the mean change in |*z*|, the reference standard deviation floor flag and candidate-label agreement across six reference or patient omissions. The final column counts patients whose |*z*| decreased by at least 0.5. S3 Table gives the classification rules.

All six patients showed decreases in each analysis (unadjusted two-sided exact *P* = 0.03125 for each). None of the four tests met the 0.05 threshold after Holm adjustment (*P* = 0.125 for each, Table 2).

**Table 2.**
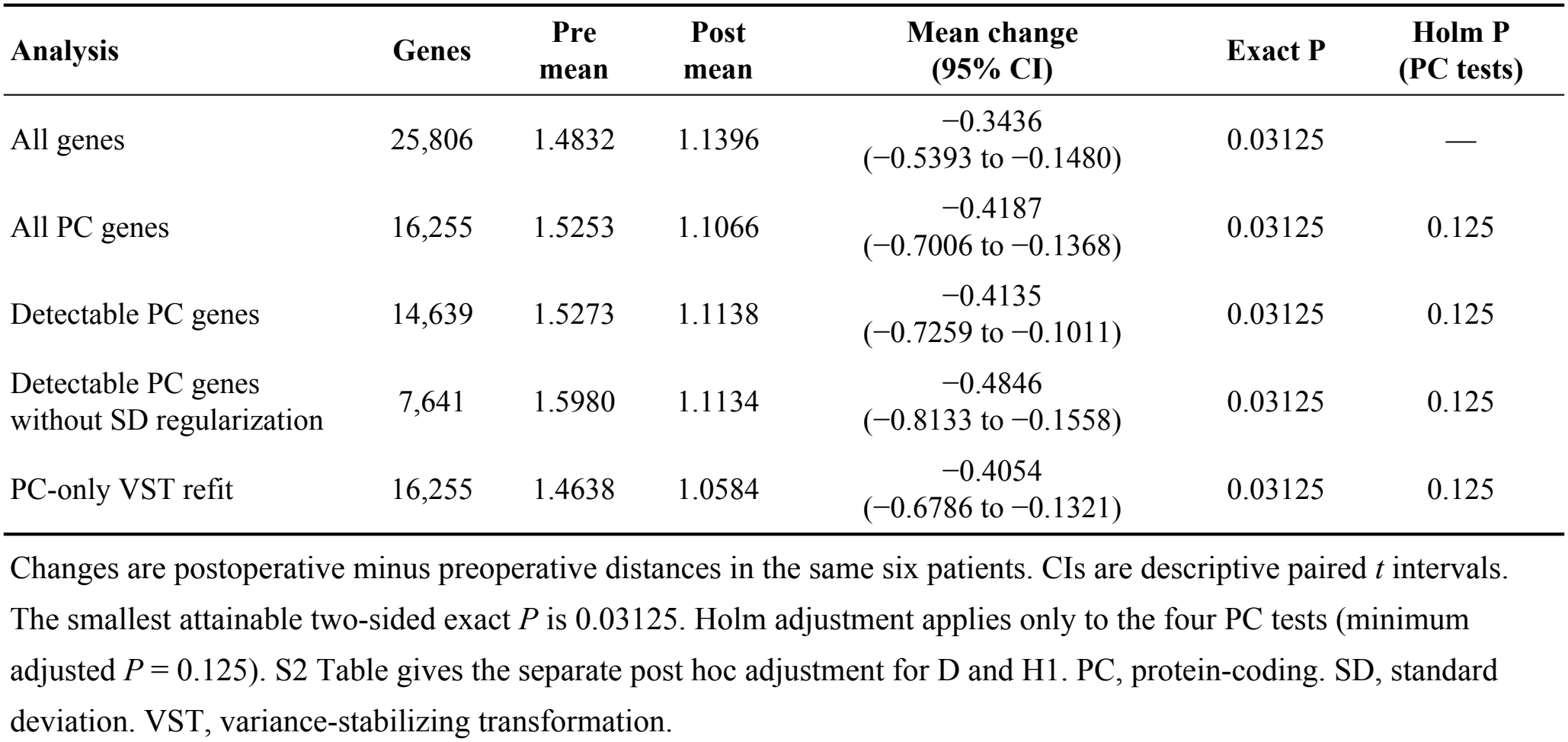
Paired changes in reference distance after TURP by gene set and transformation.

| **Analysis** | **Genes** | **Pre mean** | **Post mean** | **Mean change<br>(95% CI)** | **Exact P** | **Holm P<br>(PC tests)** |
|---|---|---|---|---|---|---|
| All genes | 25,806 | 1.4832 | 1.1396 | −0.3436<br>(−0.5393 to −0.1480) | 0.03125 | — |
| All PC genes | 16,255 | 1.5253 | 1.1066 | −0.4187<br>(−0.7006 to −0.1368) | 0.03125 | 0.125 |
| Detectable PC genes | 14,639 | 1.5273 | 1.1138 | −0.4135<br>(−0.7259 to −0.1011) | 0.03125 | 0.125 |
| Detectable PC genes without SD regularization | 7,641 | 1.5980 | 1.1134 | −0.4846<br>(−0.8133 to −0.1558) | 0.03125 | 0.125 |
| PC-only VST refit | 16,255 | 1.4638 | 1.0584 | −0.4054<br>(−0.6786 to −0.1321) | 0.03125 | 0.125 |

Changes are postoperative minus preoperative distances in the same six patients. CIs are descriptive paired *t* intervals. The smallest attainable two-sided exact *P* is 0.03125. Holm adjustment applies only to the four PC tests (minimum adjusted *P* = 0.125). S2 Table gives the separate post hoc adjustment for D and H1. PC, protein-coding. SD, standard deviation. VST, variance-stabilizing transformation.

All 30 leave-one-pair-out (LOPO) estimates of the mean change were negative across the all-gene and four PC analyses. After the PC-only VST refit, 35 of 36 patient-level changes remained negative when individual reference samples were omitted (S2 Fig). When CTRL_C6 was omitted, the change was +0.0090 in P25 and averaged −0.3894 across the six patients (S2 Table).

### Pseudogenes predominated in the Persistent and Resolving categories

Quality checks increased the number of Indeterminate genes from 5,616 (21.76%) to 11,945 (46.29%) among 25,806 genes. The remaining genes were classified as Stable (13,498), Reversed (84), Resolving (66), Persistent (194) or Emergent (19) (S3 Fig, S3 and S4 Tables).

Pseudogenes accounted for 178 of 194 Persistent genes (91.75%) and 52 of 66 Resolving genes (78.79%). Of 84 Reversed genes, 72 (85.71%) were protein-coding (PC). The Persistent and Resolving categories contained 14 and 12 PC genes, respectively (Fig 2B and Table 3).

**Table 3.** Biotype composition and protein-coding subsets by final gene-fate category.

| **Final category** | **All genes** | **PC genes** | **Pseudogenes** | **Pseudogenes (%)** | **Detectable PC genes** | **Detectable PC genes without SD regularization** |
|---|---|---|---|---|---|---|
| Reversed | 84 | 72 | 2 | 2.38 | 72 | 43 |
| Resolving | 66 | 12 | 52 | 78.79 | 12 | 5 |
| Persistent | 194 | 14 | 178 | 91.75 | 14 | 5 |
| Stable | 13,498 | 10,400 | 1,019 | 7.55 | 10,396 | 5,150 |
| Emergent | 19 | 15 | 3 | 15.79 | 15 | 2 |
| Indeterminate | 11,945 | 5,742 | 1,798 | 15.05 | 4,130 | 2,436 |

Counts refer to genes. Pseudogene percentages use the total number of genes in the corresponding final category as the denominator. PC denotes protein-coding in Ensembl release 110. Detectable PC genes had counts ≥10 in at least three of the 12 BPO libraries and at least two of the six reference libraries. The last column excludes detectable PC genes whose reference SD required regularization. Subsetting preserved the original final labels.

All 14 Persistent PC genes met the detection criteria. Nine required SD regularization, leaving five in the subset without the SD-floor flag. Ten retained the Persistent candidate label in fewer than five of six patient omissions (Fig 2C and S5 Table).

The combined count of Reversed and Resolving genes was 150, compared with a mean of 44.83 across all 64 paired time-label assignments (unadjusted upper-tail exact *P* = 0.015625). We observed 19 Emergent genes (permutation mean 19.98, *P* = 0.375). For the 13 annotated Emergent genes, none of seven GO themes showed enrichment after BH adjustment (minimum adjusted *P* = 0.273 in matched tests, S4 Fig and S6 Table).

Mean |z| decreased in 4,450 of 4,475 GO biological process sets (99.44%). After BH adjustment, no set showed a significant within-set change or a significant difference in change relative to its annotated complement. Conditional tests of excess deviation and the signed recovery index also yielded no BH-adjusted *P* ≤ 0.05 among 4,086 eligible sets (S6 Table).

With the main reference split and a margin of ±0.50, 816 sets met the nominal criterion for postoperative equivalence and none did after BH adjustment. At ±0.25 and ±0.75, the corresponding adjusted counts were 0 and 2,450. Across all 20 splits at ±0.50, 0–157 sets per split met the adjusted criterion, with at least one in 13 splits (S6 Table).

### Derivation and internal sensitivity of the pig-derived signature

Of 15,360 one-to-one human–pig–rat ortholog triplets, 15,001 met the protein-coding criteria, 12,797 also met both confidence criteria and 11,321 were measurable across all three assays. Human and porcine count filters successively reduced this number to 10,226 and 8,102. All 8,102 passed the rat array filter (Fig 3A and S8 Table).

**Fig 3.**
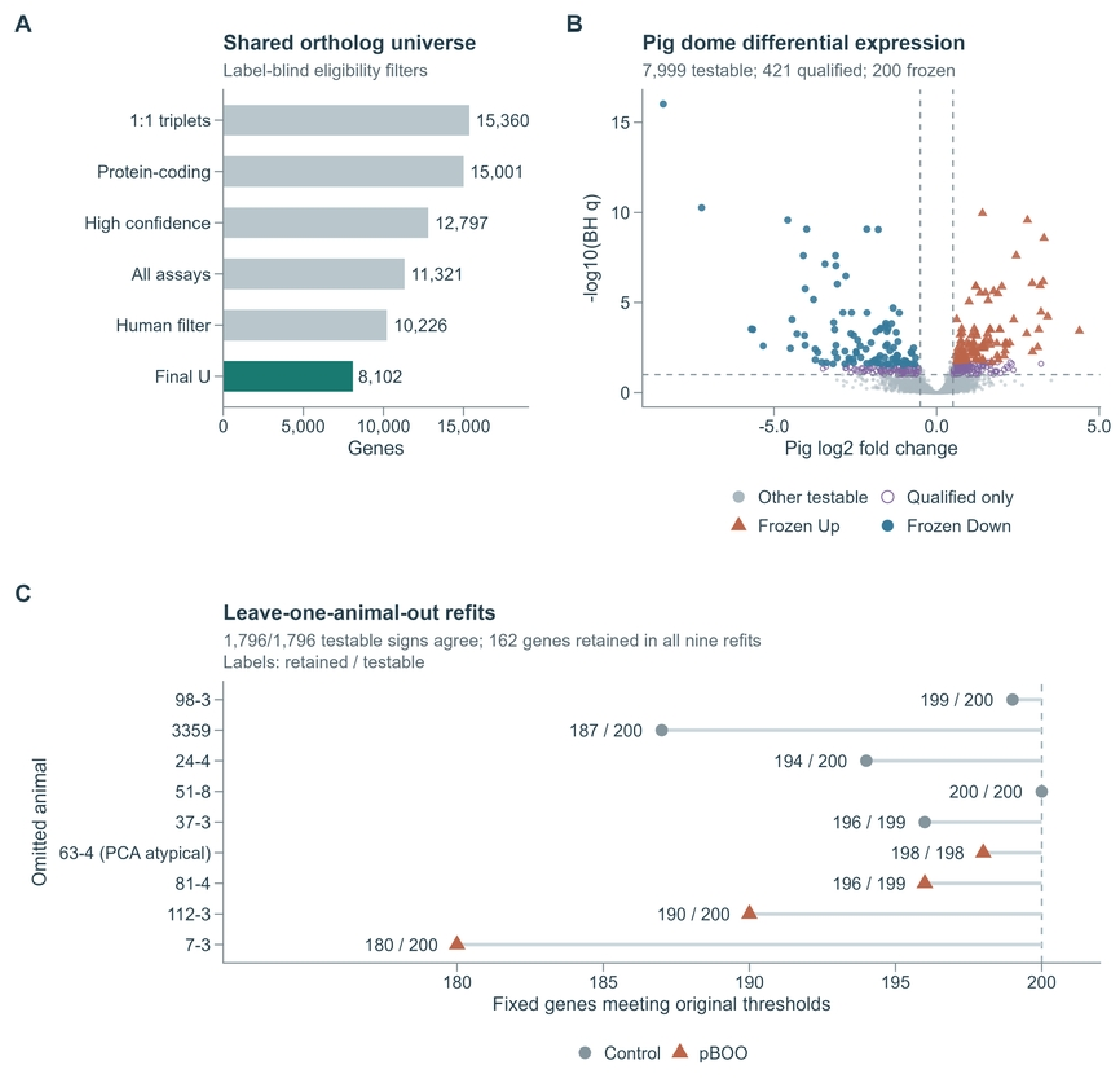
Selection and internal assessment of the porcine obstruction signature. (A) Ortholog triplets remaining after each filter. (B) Bladder dome expression in four pigs with partial bladder outlet obstruction and five nonsurgical controls. Dashed lines mark log₂ fold changes of ±0.5 and Benjamini–Hochberg *q* = 0.10. The plot shows 7,999 testable genes. All 8,102 genes contributed to the adjustment. (C) Points count fixed signature genes meeting both thresholds after each animal omission. Labels use testable genes as the denominator. The dashed line marks all 200 genes, the denominator in S10 Table.

In the porcine comparison, 436 of 7,999 testable genes had BH *q* ≤ 0.10 using all 8,102 genes as the denominator. Of these, 421 also had an absolute log₂ fold change ≥0.5. Ranking the 225 upregulated and 196 downregulated genes by signed Wald statistic yielded 100 Up and 100 Down genes (Fig 3B and S9 Table).

All nine leave-one-animal-out (LOAO) refits completed successfully. Of 1,800 gene–refit combinations, 1,796 were testable. All 1,796 retained the original fold-change direction. In each refit, 180–200 of the fixed genes met both thresholds. Overall, 162 genes (81.0%) met both thresholds in every refit (Fig 3C and S10 Table).

Pig 63-4 separated from the other three pBOO animals in PCA and had 101 genes above the Cook’s distance threshold (S5 Fig and S7 Table). After its omission, all 198 testable genes in the 200-gene signature met both thresholds (S10 Table).

The mean obstruction signature score (OSS) was 0.4209 higher in pBOO animals than in controls. With the signature fixed, the difference among the eight remaining animals ranged from +0.4030 to +0.4461 across omissions and was +0.4228 without pig 63-4 (S5 Fig and S10 Table).

### The human transfer test was inconclusive, and OSS differed among rat groups

Mean OSS for the fixed 200-gene signature was 0.1488 before TURP and 0.1318 three months later. Scores decreased in four of six patients and increased in two (Fig 4A). The mean paired change was −0.01701 (descriptive 95% CI, −0.05850 to 0.02447). The primary human transfer test (H1) did not reach significance (two-sided exact *P* = 22/64 = 0.34375).

**Fig 4.**
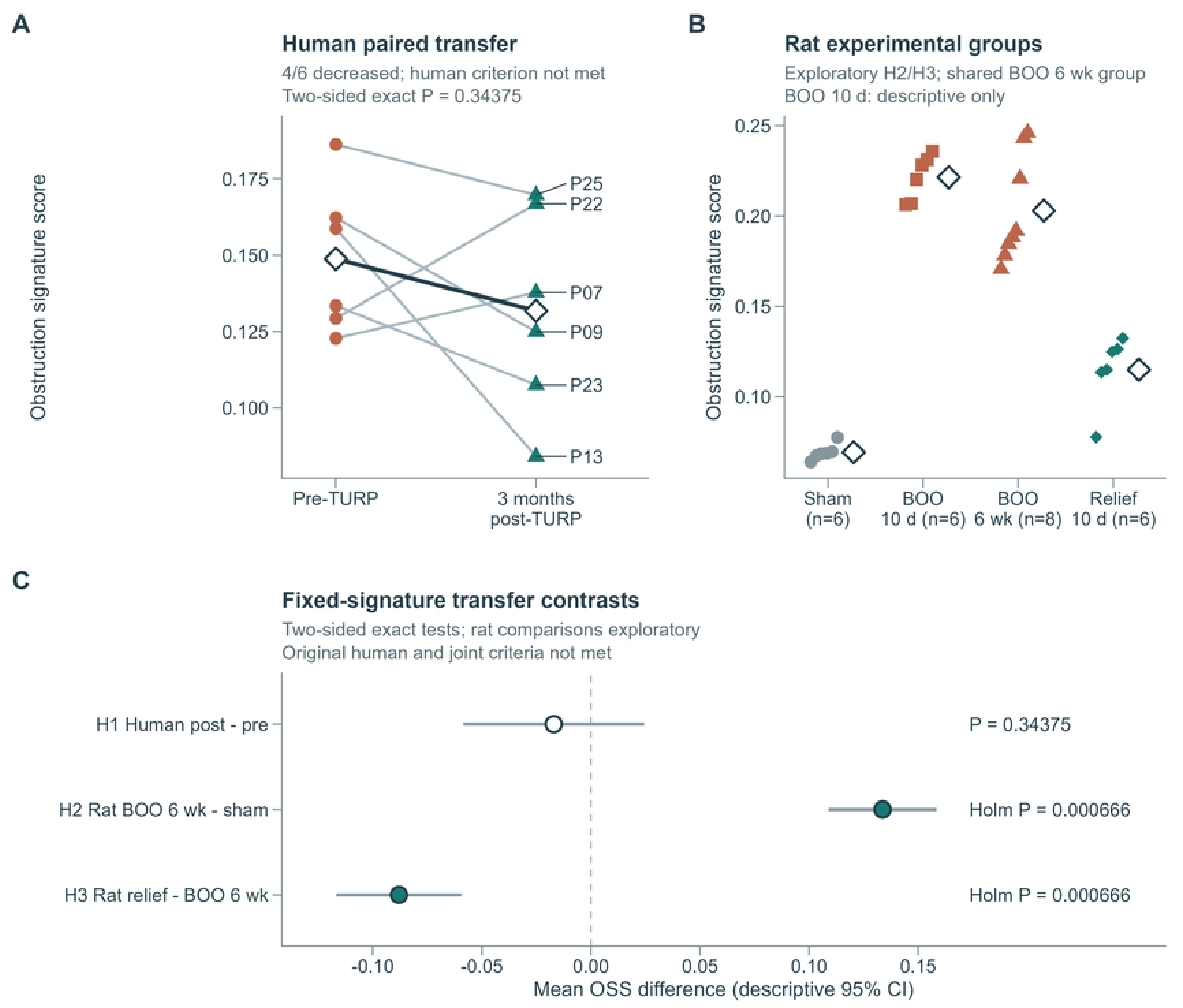
Pig-derived obstruction scores in paired human biopsies and independent rat groups. (A) Thin lines connect obstruction signature scores (OSS) before and three months after transurethral resection of the prostate in six men. The dark line connects means. (B) Each point represents one rat. Groups comprise sham surgery (n = 6), bladder outlet obstruction (BOO) for 10 days (n = 6) or six weeks (n = 8), and 10 days of relief after six weeks of BOO (n = 6). The 10-day BOO group is descriptive. Open diamonds in A and B indicate means. (C) Circles indicate the paired human change (H1, open) and rat group differences (H2 and H3, filled). Lines show descriptive 95% confidence intervals from paired *t* (H1) or Welch *t* (H2 and H3) distributions. Two-sided exact *P* values are unadjusted for H1 and Holm-adjusted across the two exploratory rat contrasts.

In rats, mean OSS was 0.0693 in the sham group, 0.2215 after 10 days of BOO, 0.2030 after six weeks of BOO and 0.1150 after 10 days of de-obstruction (Fig 4B). All eight rats in the six-week BOO group had higher scores than any rat in the sham or de-obstruction group.

In exploratory comparisons, mean OSS was higher in the six-week BOO group than in the sham group (H2, difference +0.13369, descriptive 95% CI, 0.10894 to 0.15845) and lower in the de-obstruction group than in the six-week BOO group (H3, difference −0.08800, descriptive 95% CI, −0.11668 to −0.05932).

For each rat contrast, only one of 3,003 allocations yielded an absolute mean difference at least as large as observed (two-sided exact *P* = 1/3,003 ≈ 0.000333, Holm-adjusted *P* = 2/3,003 ≈ 0.000666). The original one-sided tests gave the same unadjusted *P* values. Because H1 did not meet its criterion, the original intersection–union criterion was also unmet (maximum unadjusted *P* = 0.34375, Fig 4C, Table 4, S6 Fig and S11 Table). This descriptive result does not test equivalence or differences between species.

**Table 4.** Human and rat comparisons of the fixed pig-derived obstruction signature score.

| **Contrast** | **Biological units** | **Mean OSS difference** | **Descriptive 95% CI** | **Extreme / total** | **Two-sided exact P** | **Holm-adjusted P** |
|---|---|---|---|---|---|---|
| H1 Human<br>Post-TURP − pre-TURP | 6 patients, paired | −0.01701 | −0.05850 to 0.02447 | 22/64 | 0.34375 | — |
| H2 Rat<br>6-week BOO − sham | 8 vs 6 rats | +0.13369 | 0.10894 to 0.15845 | 1/3,003 | 0.000333 | 0.000666 |
| H3 Rat<br>De-obstruction − 6-week BOO | 6 vs 8 rats | −0.08800 | −0.11668 to −0.05932 | 1/3,003 | 0.000333 | 0.000666 |

OSS, obstruction signature score. BOO, bladder outlet obstruction. H1 used paired observations. Exploratory H2 and H3 shared the six-week BOO group. Relief lasted 10 days. Descriptive 95% CIs use paired *t* (H1) or Welch *t* (H2 and H3) distributions. Extreme counts include ties in absolute differences. Two-sided rat tests were added after data inspection. Holm adjustment covers H2 and H3 only.

### Omitting the additional log₂ transformation had little effect on rat OSS contrasts

Taking gene-level medians directly from the deposited probe values slightly lowered OSS in all 26 rats (mean absolute difference 0.000357, maximum 0.000520) without changing their rank order (Spearman ρ = 1.000, S10 Fig and S7 Table).

Mean differences were +0.133822 for H2 (descriptive 95% CI, 0.109031 to 0.158613) and −0.088087 for H3 (descriptive 95% CI, −0.116796 to −0.059377). The maximum absolute shift was 0.000127. Both two-sided Holm-adjusted *P* values remained 0.000666 (S11 Table).

### Gene-level concordance with porcine obstruction was higher in rats than in humans

We compared fractional-rank changes across 8,102 orthologs, reversing the signs of the rat de-obstruction and human postoperative changes to align them with porcine obstruction. After excluding genes with a zero change in either contrast, directional agreement with porcine obstruction was 59.1% for rat obstruction (4,785/8,099), 57.6% for rat de-obstruction (4,663/8,099) and 51.8% for human postoperative change (4,195/8,100).

Within the fixed signature, agreement was 81.0% (162/200), 73.5% (147/200) and 54.0% (108/200), respectively. In the same order, Spearman correlations were 0.535, 0.406 and 0.117 within the signature and 0.254, 0.215 and 0.052 across all orthologs (Fig 5A and S12 Table).

**Fig 5.**
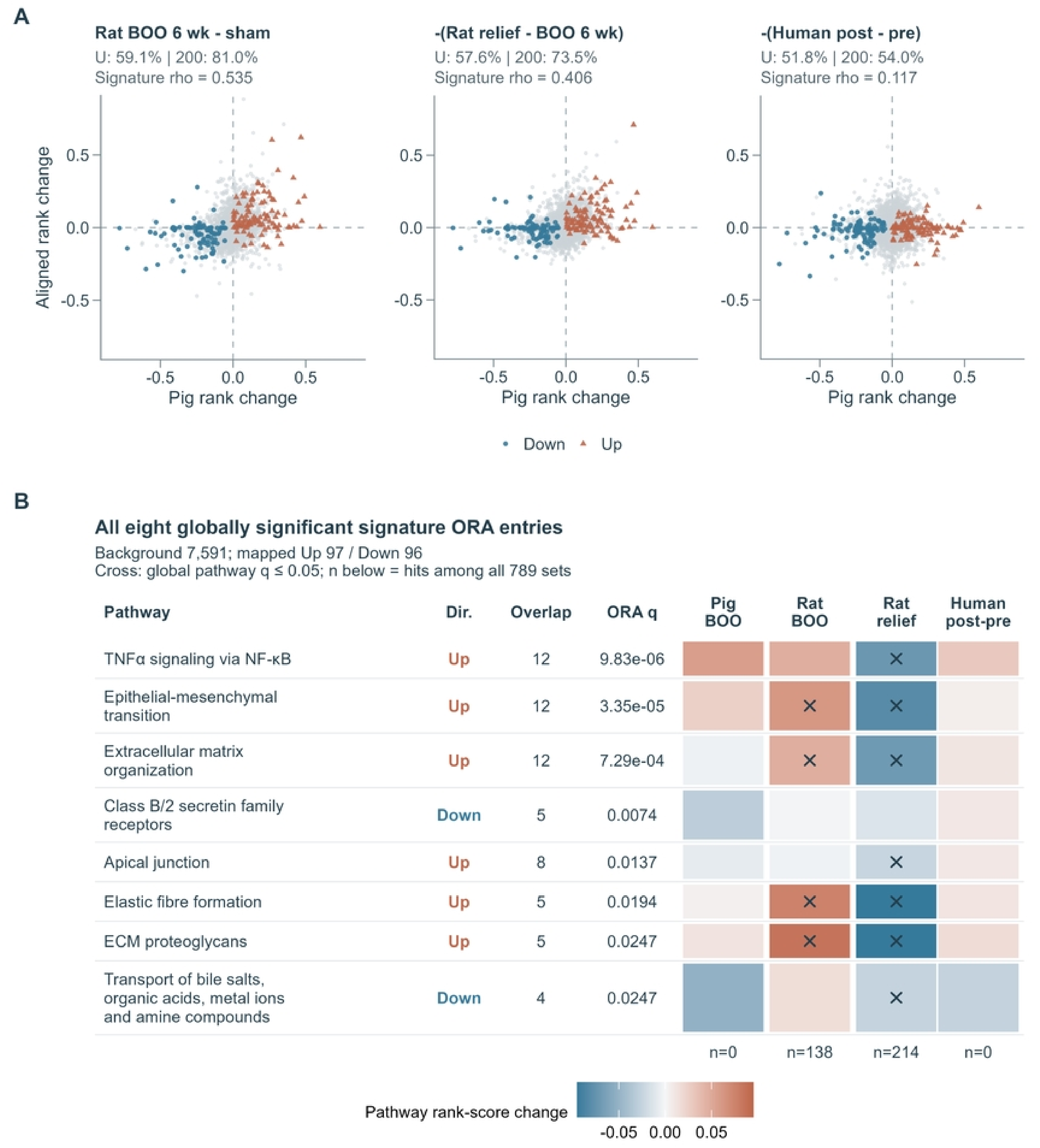
Cross-species gene concordance and enrichment of the porcine signature. (A) The horizontal axis shows mean fractional-rank differences between obstructed and control pigs for 8,102 orthologs. Vertical axes show rat obstruction minus sham, rat obstruction minus relief and human preoperative minus postoperative values. The last two contrasts are reversed for alignment. Triangles mark Up genes and colored circles mark Down genes. Percentages show sign agreement for all orthologs and for the signature, excluding zero effects. Spearman ρ describes the 200 signature genes. (B) Rows show all eight enriched gene sets at Benjamini–Hochberg *q* ≤ 0.05 across 1,578 one-sided Fisher tests. The background included 7,591 genes, of which 97 belonged to the Up arm and 96 to the Down arm. Colors show the original signed pathway differences for porcine obstruction, rat obstruction, rat relief and human surgery on a common scale centered at zero. Crosses indicate *q* ≤ 0.05 across 3,156 sample-level tests. Column totals refer to all 789 pathways. Among the eight rows shown, the corresponding counts are 0, 4, 7 and 0.

In humans, 45 of 100 Up genes and 63 of 100 Down genes showed the expected direction. After TURP, mean fractional rank increased by 0.00563 for Up genes and by 0.02264 for Down genes. Because OSS subtracts the Down mean, the signed contributions were +0.00563 and −0.02264, yielding a mean paired change of −0.01701. The contributions had opposite signs in five of six patients (S7 Fig and S12 Table).

### Inflammatory and extracellular matrix gene sets were enriched in the Up arm

Of 8,102 orthologs, 7,687 mapped to unique human gene symbols. The 789 eligible sets comprised 49 Hallmark and 740 Reactome pathways. Of the 7,591 mapped genes with testable porcine results, 97 were Up genes and 96 were Down genes.

In the over-representation analysis (ORA), eight of 1,578 tests met the global BH threshold of *q* ≤ 0.05 (Fig 5B and S13 Table). Of six sets enriched among Up genes, the three with the lowest *q* values were TNFα signaling via NF-κB (*q* = 9.83 × 10⁻⁶), epithelial–mesenchymal transition (*q* = 3.35 × 10⁻⁵) and extracellular matrix organization (*q* = 7.29 × 10⁻⁴). Each contained 12 Up genes. The other three were apical junction, elastic fibre formation and extracellular matrix proteoglycans. The two Reactome sets enriched among Down genes were class B/2 secretin family receptors (5 genes, *q* = 0.0074) and transport of bile salts, organic acids, metal ions and amine compounds (4 genes, *q* = 0.0247).

In a separate analysis of 3,156 sample-level pathway tests, 138 pathways met the global BH threshold in rat obstruction and 214 in rat de-obstruction. None met the threshold in pigs or humans. At 352 rejections, the global BH critical value (0.00558) was below the smallest attainable exact *P* values in pigs (1/126) and humans (2/64).

All 78 pathways meeting the threshold in both rat contrasts showed opposite effects. The shared six-week BOO group had higher mean scores than both the sham and de-obstruction groups for 47 pathways and lower scores than both groups for 31 (S8 Fig).

Descriptive agreement with porcine obstruction across 49 Hallmark sets was 73.5% (36/49) for rat obstruction, 69.4% (34/49) for sign-reversed rat de-obstruction and 63.3% (31/49) for sign-reversed human postoperative changes (S9 Fig and S13 Table).

## Discussion

### What a smaller reference distance means after TURP

Three months after TURP, each patient’s bladder transcriptome was closer to the historical reference than before surgery. Akshay et al. reported a similar shift for a selected panel in the same patients ^[3]^. Here, the pattern extended to a broader set of genes filtered only by read count. Averaging absolute deviations allows genes expressed above and below the reference to contribute to the same measure. The resulting distance describes the extent of deviation but cannot identify which biological process changed.

Urinary flow and residual volume improved in both pressure groups in the original study ^[3]^,but we could not link individual expression profiles to urodynamic or symptom changes. Storage symptoms can persist after de-obstruction ^[6]^. Whether a patient whose transcriptome moves closer to the reference also experiences greater symptom relief remains unknown.

The pig-derived obstruction signature score (OSS) addresses a narrower question. It measures the separation in expression rank between two sets of genes. In the human biopsies, mean rank rose in both sets, so the two contributions partly canceled (S7 Fig). A broad decrease in absolute deviation can therefore coexist with an inconclusive test of signature transfer. A gene can rise in rank simply because other transcripts decline in abundance.

### Interpreting persistent deviation

The postoperative decrease in distance was also evident among protein-coding genes. Pseudogenes predominated among genes classified as Persistent or Resolving (Table 3). Sequence similarity to parent genes can complicate read assignment ^[32]^. The contribution of pseudogenes to these categories warrants scrutiny of mapping and expression levels before any regulatory role is inferred. The Persistent label describes deviation at two visits. It includes genes that moved farther from the reference or changed the direction of deviation. For a gene supported by exactly the required number of patients, omitting one of those patients can change its label. This sensitivity, together with the need to stabilize small reference standard deviations, limits the interpretation of individual genes as markers of irreversible remodeling.

Selecting genes for large baseline deviations can produce apparent improvement through regression toward the mean ^[24]^. When we repeated the classification after swapping time labels within pairs, the combined count of Reversed and Resolving genes was highest under the observed labels. This aggregate pattern cannot establish a treatment effect for any particular gene.

The biological process analyses further distinguish a decrease in deviation from equivalence to a reference. The number of sets meeting the equivalence criterion depended on the margin and the reference samples used to estimate expression variability (S6 Table). A claim of molecular normalization would require a biologically justified margin and an independent reference cohort.

### Transfer of the porcine signature across species

The lower score in rats sampled after relief is consistent with reports of partial reversal of molecular changes after experimental de-obstruction ^[10,11]^. Each rat contributed one terminal sample. The intermediate group mean after relief therefore describes differences between animals and cannot establish the course of recovery within an individual.

Anatomical matching addresses one source of variation. Wu et al. found region-specific transcriptional responses in pigs ^[9]^, and Koven et al. observed the greatest collagen accumulation in the bladder midsection in a rat model of partial obstruction ^[33]^. Restricting porcine discovery to the dome aligned the biopsy sites in pigs and humans. It also limits extrapolation to other regions of the bladder.

The animal models involved surgically induced obstruction in females, whereas the men had BPO ^[3,9,10]^. The rat and human studies also differed in the interval after relief and the assay platform. These differences complicate comparisons of effect sizes. The inconclusive human test does not establish that the effect differs between species.

### Cellular interpretation of the porcine signature

The enrichment of inflammatory and extracellular matrix genes in the porcine Up arm is consistent with findings in obstructed human bladders ^[1,7]^. Single-cell profiling of human bladders with obstruction-related dysfunction implicated fibroblasts, macrophages and epithelial cells in matrix organization and inflammatory responses ^[34]^. Lee et al. also detected differences in immune and cytoskeletal proteins in urothelial biopsies from men with and without overactive bladder ^[8]^. These studies suggest several possible cellular sources for the bulk signal.

For example, *LOX* and *FBLN5* contributed to both the epithelial–mesenchymal transition and extracellular matrix gene sets. Their overlap offers a plausible explanation for enrichment of the former without requiring a change in epithelial cell identity. Bulk profiles cannot distinguish altered cell proportions from expression changes within a cell type ^[35]^. Enrichment asks whether a pathway contributes more genes to the selected signature than expected. A sample-level score instead incorporates all eligible pathway members. A few strongly responsive genes can therefore drive enrichment while the average pathway score changes little. The resolution of the exact tests also limited pathway detection in pigs and humans.

For the rat pathways, the same six-week obstruction mean enters the two contrasts with opposite signs. Sampling variation in that mean can produce opposing effects, and overlapping gene sets can amplify the appearance of agreement. Two genes in the porcine Up arm, *LTBP2* and *MSN*, were also identified by Bigger-Allen et al. ^[12]^. Both studies used GSE47080, limiting independent corroboration in rats.

### Strengths, limitations and future directions

Uniform processing of the human libraries and verification of the sampling labels against the source investigators’ records strengthen the paired comparison ^[14]^. However, all reference samples came from a separate study ^[7]^. Omitting individual samples addresses their influence but cannot separate study effects from reference status. A smaller distance therefore does not establish a return to a healthy state. The confidence interval for the paired change treats the estimated reference as fixed. Both human endpoints relied on the same small cohort of men without detrusor overactivity, limiting precision and generalizability. The distance test met the nominal significance threshold only before the post hoc Holm adjustment across both endpoints. Sensitivity analyses on the same pairs cannot substitute for independent replication. Without an untreated longitudinal comparison group, we cannot attribute the change solely to surgery.

The porcine controls did not undergo sham surgery, so procedural effects could have influenced gene selection. Omitting animals while holding the signature fixed assesses the selected genes, leaving the reproducibility of gene selection unresolved. Although only the porcine contrast assigned gene directions, eligibility depended on expression in all three datasets and excluded noncoding and species-specific transcripts.

The rat comparisons remain exploratory because we could not verify when their predicted directions were specified. The deposited array scale was also uncertain, although the score contrasts changed little when we omitted the additional log₂ transformation (S10 Fig).

A longitudinal study with contemporaneous controls could test whether transcriptomic changes precede, accompany or outlast changes in bladder function. Linking repeated biopsies to pressure–flow measurements, symptom scores and cell-resolved profiles would help distinguish tissue remodeling from shifts in cell composition.

## Conclusions

In all six men with BPO, bladder transcriptomes were closer to the historical reference three months after TURP than before surgery. This pattern held across all three alternative distance measures and all four analyses restricted to protein-coding genes. Pseudogenes accounted for 178 of 194 genes (91.75%) in the study-defined Persistent category.

In exploratory rat comparisons, the mean score for the fixed 200-gene signature derived in pigs was higher in the six-week obstruction group than in both the sham and de-obstruction groups. After TURP, scores fell in four men and rose in two. Whether the pig-derived signature tracks the human response to relief of BPO remains uncertain.

## Data availability

The European Nucleotide Archive (https://www.ebi.ac.uk/ena/browser/) provides the human RNA-seq datasets under accessions PRJEB65173 and PRJEB11369. The Gene Expression Omnibus (https://www.ncbi.nlm.nih.gov/geo/) provides the porcine and rat data under GSE337305 and GSE47080, respectively. We used the rat mRNA platform GPL6247. Gene annotations and ortholog mappings were obtained from Ensembl releases 110 and 115, and pathway sets from MSigDB release 2025.1.Hs.

## Code availability

The R workflow includes human preprocessing, reference-relative analyses, ortholog mapping, porcine signature derivation, exact tests, sensitivity analyses and generation of tables and figures. The Methods and S15 Table describe the software versions and analytical parameters.

## Acknowledgments

We thank the investigators who generated and publicly deposited the human, porcine, and rat bladder expression datasets used in this study.

## Competing interests

The authors declare that they have no competing interests.

## Author contributions

**Conceptualization** Jingming Yang, Qibo Fu.

**Data Curation** Jingming Yang, Lan Wang.

**Formal Analysis** Jingming Yang, Duo Zhao.

**Methodology** Jingming Yang, Duo Zhao,Qibo Fu.

**Project Administration** Qibo Fu.

**Supervision** Qibo Fu.

**Validation** Duo Zhao, Lan Wang.

**Visualization** Jingming Yang, Lan Wang.

**Writing – Original Draft Preparation** Jingming Yang.

**Writing – Review & Editing** Duo Zhao, Qibo Fu.

All authors read and approved the final manuscript.

## Supporting information

**S1 Fig.** Human bladder transcriptomes and paired changes in reference distance. (A) Principal component analysis of the 2,000 most variable genes across 18 human libraries. The first two components explained 42.2% and 16.4% of variance. Lines connect paired biopsies. (B) Each point represents one patient. The upper panels show the primary mean absolute standardized deviation and the root mean square of standardized deviations. The lower panels show mean absolute deviations after median centering or log₂ transformation of normalized counts plus one. Negative differences indicate smaller postoperative distances.

**S2 Fig.** Influence of individual reference samples and patient pairs. (A) Patient-level changes after each reference omission in the protein-coding refit. (B) Mean paired changes after each patient omission under all five distance specifications.

**S3 Fig.** Operational gene-fate classification and sensitivity to thresholds. (A) Preoperative and postoperative deviations. (B) Candidate and final counts. (C) Overlapping quality flags. (D) Candidate counts across nine combinations of band width and change threshold.

**S4 Fig.** Paired time-label permutations and Emergent gene annotations. (A) Classification counts across all 64 assignments. (B) Overlap with seven Gene Ontology themes among 13 annotated Emergent genes, assessed against matched draws.

**S5 Fig.** Porcine discovery diagnostics. (A) Principal component analysis of nine dome samples. (B) Obstruction signature scores. (C) Sample quality indicators. (D) Sensitivity to omission of individual pigs with the signature held fixed.

**S6 Fig.** Exact null distributions for the human and rat signature comparisons. (A) H1 used all 64 paired sign assignments. (B, C) Each exploratory rat contrast (H2, H3) used 3,003 allocations. Solid lines show the observed statistic and dashed lines its negative.

**S7 Fig.** Patient-level decomposition of the change in obstruction signature score. The Up contribution is the change in mean fractional rank. The Down contribution is the negative of that change for Down genes. Their sum is the postoperative minus preoperative score.

**S8 Fig.** Pathway score differences in the two rat contrasts. The 789 sets were tested across four contrasts with global Benjamini–Hochberg adjustment. The six-week obstruction group contributes with opposite signs to the two rat contrasts.

**S9 Fig.** Score differences across 49 Hallmark gene sets. Colors show the original contrast directions. Crosses mark global Benjamini–Hochberg *q* ≤ 0.05 across 3,156 tests. Only the directional agreement calculations reverse the signs of relief and postoperative effects.

**S10 Fig.** Sensitivity of rat scores to probe processing. (A) Mean differences for H2 and H3. (B) Scores for the 26 rats. We compared median aggregation with and without an initial log₂ transformation.

**S1 Table.** Human sample provenance, patient pairing and timing relative to TURP.

**S2 Table.** Human reference distances, protein-coding sensitivity analyses and endpoint hierarchy.

**S3 Table.** Gene-fate counts, quality flags and patient omission rules.

**S4 Table.** Gene biotypes and expression by fate category across 25,806 human genes.

**S5 Table.** Classification stability of the 14 protein-coding genes categorized as Persistent.

**S6 Table.** Human biological process scores, selection-aware tests and equivalence analyses.

**S7 Table.** Porcine and rat sample registries and rat expression-scale sensitivity.

**S8 Table.** Ortholog selection, reference assemblies and rat probe mapping.

**S9 Table.** Porcine differential expression and the 15 highest-ranked genes in each signature arm.

**S10 Table.** Sensitivity of the porcine signature to omission of individual animals.

**S11 Table.** Human and rat obstruction signature scores, transfer tests and rat scale sensitivity.

**S12 Table.** Cross-species gene concordance and contributions of the two signature arms.

**S13 Table.** Pathway score tests, signature enrichment and directional agreement.

**S14 Table.** Contextual proteomic, single-nucleus and spatial transcriptomic resources.

**S15 Table.** Analytical parameters, software versions and reproducibility records.

## Notes

### Competing Interest Statement

The authors have declared no competing interest.

### Author Declarations

Ethics Committee of the Canton of Bern, Switzerland (KEK 146/05 and KEK 331/14)

## References

1. Fusco F, Creta M, De Nunzio C, Iacovelli V, Mangiapia F, Li Marzi V, et al. Progressive bladder remodeling due to bladder outlet obstruction: a systematic review of morphological and molecular evidences in humans. BMC Urol. 2018;18(1):15. doi:10.1186/s12894-018-0329-4 PubMed PMID: 29519236; PubMed Central PMCID: PMC5844070.

2. Bosch R, Abrams P, Averbeck MA, Finazzi Agró E, Gammie A, Marcelissen T, et al. Do functional changes occur in the bladder due to bladder outlet obstruction? - ICI-RS 2018. Neurourol Urodyn. 2019;38 Suppl 5(Suppl 5):S56–65. doi:10.1002/nau.24076 PubMed PMID: 31278801; PubMed Central PMCID: PMC6915908.

3. Akshay A, Gheinani AH, Besic M, Braga S, Uldry AC, Heller M, et al. De-obstruction of bladder outlet in humans reverses organ remodelling by normalizing the expression of key transcription factors. BMC Urol. 2024;24(1):33. doi:10.1186/s12894-024-01417-8 PubMed PMID: 38326801; PubMed Central PMCID: PMC10848355.

4. Kim M, Jeong CW, Oh SJ. Diagnostic value of urodynamic bladder outlet obstruction to select patients for transurethral surgery of the prostate: Systematic review and meta-analysis. PloS One. 2017;12(2):e0172590. doi:10.1371/journal.pone.0172590 PubMed PMID: 28241023; PubMed Central PMCID: PMC5328266.

5. Porto JG, Bhatia AM, Bhat A, Suarez Arbelaez MC, Blachman-Braun R, Shah K, et al. Evaluating transurethral resection of the prostate over twenty years: a systematic review and meta-analysis of randomized clinical trials. World J Urol. 2024;42(1):639. doi:10.1007/s00345-024-05332-3 PubMed PMID: 39547977; PubMed Central PMCID: PMC11568034.

6. Loufopoulos I, Papaefstathiou E, Cornu JN, Gratzke C, Apostolidis A. Prognostic Factors of Persistent Overactive Bladder/Storage Symptoms following Deobstruction Surgery for Benign Prostatic Enlargement in Males: A Systematic Review. Eur Urol Focus. 2025;S2405–4569(25)00358-X. doi:10.1016/j.euf.2025.12.005 PubMed PMID: 41407617.

7. Gheinani AH, Kiss B, Moltzahn F, Keller I, Bruggmann R, Rehrauer H, et al. Characterization of miRNA-regulated networks, hubs of signaling, and biomarkers in obstruction-induced bladder dysfunction. JCI Insight. 2017;2(2):e89560. doi:10.1172/jci.insight.89560 PubMed PMID: 28138557; PubMed Central PMCID: PMC5256140.

8. Lee SY, Lee JY, Yun SH, Lee M, Lee DE, Min JH, et al. Urothelial Proteome Changes Underlying Overactive Bladder Associated With Bladder Outlet Obstruction. Int Neurourol J. 2025;29(4):226–35. doi:10.5213/inj.2550248.124 PubMed PMID: 41508667; PubMed Central PMCID: PMC12784054.

9. Wu YX, Gundogdu G, Rivero M, Ruiz-May C, Gundogdu AT, Pham V, et al. Characterization of global and region-specific transcriptomic alterations in the bladder following acute partial bladder outlet obstruction in female mini-swine. Physiol Rep. 2026;14(16):e71074. doi:10.14814/phy2.71074 PubMed PMID: 42619356; PubMed Central PMCID: PMC13490926.

10. Ekman M, Bhattachariya A, Dahan D, Uvelius B, Albinsson S, Swärd K. Mir-29 repression in bladder outlet obstruction contributes to matrix remodeling and altered stiffness. PloS One. 2013;8(12):e82308. doi:10.1371/journal.pone.0082308 PubMed PMID: 24340017; PubMed Central PMCID: PMC3858279.

11. Uvelius B, Andersson KE. Molecular and Morphological Characteristics of the De-Obstructed Rat Urinary Bladder-An Update. Int J Mol Sci. 2022;23(19):11330. doi:10.3390/ijms231911330 PubMed PMID: 36232634; PubMed Central PMCID: PMC9569427.

12. Bigger-Allen AA, Das B, Tang Y, Costa K, Ocampo GL, Gheinani AH, et al. Integrated transcriptomic and proteomic analyses identify novel biomarkers of bladder outlet obstruction. bioRxiv: The Preprint Server for Biology; 2026. doi:10.64898/2026.04.29.721732 PubMed PMID: 42146350; PubMed Central PMCID: PMC13174304.

13. Leinonen R, Akhtar R, Birney E, Bower L, Cerdeno-Tárraga A, Cheng Y, et al. The European Nucleotide Archive. Nucleic Acids Res. 2011;39(Database issue):D28-31. doi:10.1093/nar/gkq967 PubMed PMID: 20972220; PubMed Central PMCID: PMC3013801.

14. Burkhard F. Understanding bladder outlet obstruction: Pathophysiology and Diagnosis.

15. Barrett T, Wilhite SE, Ledoux P, Evangelista C, Kim IF, Tomashevsky M, et al. NCBI GEO: archive for functional genomics data sets--update. Nucleic Acids Res. 2013;41(Database issue):D991-995. doi:10.1093/nar/gks1193 PubMed PMID: 23193258; PubMed Central PMCID: PMC3531084.

16. Liao Y, Smyth GK, Shi W. The R package Rsubread is easier, faster, cheaper and better for alignment and quantification of RNA sequencing reads. Nucleic Acids Res. 2019;47(8):e47. doi:10.1093/nar/gkz114 PubMed PMID: 30783653; PubMed Central PMCID: PMC6486549.

17. Liao Y, Smyth GK, Shi W. featureCounts: an efficient general purpose program for assigning sequence reads to genomic features. Bioinformatics. 2014;30(7):923–30. doi:10.1093/bioinformatics/btt656 PubMed PMID: 24227677.

18. Love MI, Huber W, Anders S. Moderated estimation of fold change and dispersion for RNA-seq data with DESeq2. Genome Biol. 2014;15(12):550. doi:10.1186/s13059-014-0550-8 PubMed PMID: 25516281; PubMed Central PMCID: PMC4302049.

19. Hemerik J, Goeman J. Exact testing with random permutations. Test. 2018;27(4):811–25. doi:10.1007/s11749-017-0571-1 PubMed PMID: 30930620; PubMed Central PMCID: PMC6405018.

20. Holm S. A Simple Sequentially Rejective Multiple Test Procedure. Scand J Stat. 1979;6(2):65–70.

21. Gene Ontology Consortium, Aleksander SA, Balhoff J, Carbon S, Cherry JM, Drabkin HJ, et al. The Gene Ontology knowledgebase in 2023. Genetics. 2023;224(1):iyad031. doi:10.1093/genetics/iyad031 PubMed PMID: 36866529; PubMed Central PMCID: PMC10158837.

22. Benjamini Y, Hochberg Y. Controlling the False Discovery Rate: A Practical and Powerful Approach to Multiple Testing. J R Stat Soc Ser B Methodol. 1995;57(1):289–300. doi:10.1111/j.2517-6161.1995.tb02031.x

23. Lakens D. Equivalence Tests: A Practical Primer for t Tests, Correlations, and Meta-Analyses. Soc Psychol Personal Sci. 2017;8(4):355–62. doi:10.1177/1948550617697177 PubMed PMID: 28736600; PubMed Central PMCID: PMC5502906.

24. Barnett AG, van der Pols JC, Dobson AJ. Regression to the mean: what it is and how to deal with it. Int J Epidemiol. 2005;34(1):215–20. doi:10.1093/ije/dyh299 PubMed PMID: 15333621.

25. Dyer SC, Austine-Orimoloye O, Azov AG, Barba M, Barnes I, Barrera-Enriquez VP, et al. Ensembl 2025. Nucleic Acids Res. 2025;53(D1):D948–57. doi:10.1093/nar/gkae1071 PubMed PMID: 39656687; PubMed Central PMCID: PMC11701638.

26. Herrero J, Muffato M, Beal K, Fitzgerald S, Gordon L, Pignatelli M, et al. Ensembl comparative genomics resources. Database J Biol Databases Curation. 2016;2016:bav096. doi:10.1093/database/bav096 PubMed PMID: 26896847; PubMed Central PMCID: PMC4761110.

27. Irizarry RA, Hobbs B, Collin F, Beazer-Barclay YD, Antonellis KJ, Scherf U, et al. Exploration, normalization, and summaries of high density oligonucleotide array probe level data. Biostatistics. 2003;4(2):249–64. doi:10.1093/biostatistics/4.2.249 PubMed PMID: 12925520.

28. Foroutan M, Bhuva DD, Lyu R, Horan K, Cursons J, Davis MJ. Single sample scoring of molecular phenotypes. BMC Bioinformatics. 2018;19(1):404. doi:10.1186/s12859-018-2435-4 PubMed PMID: 30400809; PubMed Central PMCID: PMC6219008.

29. Subramanian A, Tamayo P, Mootha VK, Mukherjee S, Ebert BL, Gillette MA, et al. Gene set enrichment analysis: a knowledge-based approach for interpreting genome-wide expression profiles. Proc Natl Acad Sci U S A. 2005;102(43):15545–50. doi:10.1073/pnas.0506580102 PubMed PMID: 16199517; PubMed Central PMCID: PMC1239896.

30. Liberzon A, Birger C, Thorvaldsdóttir H, Ghandi M, Mesirov JP, Tamayo P. The Molecular Signatures Database (MSigDB) hallmark gene set collection. Cell Syst. 2015;1(6):417–25. doi:10.1016/j.cels.2015.12.004 PubMed PMID: 26771021; PubMed Central PMCID: PMC4707969.

31. Milacic M, Beavers D, Conley P, Gong C, Gillespie M, Griss J, et al. The Reactome Pathway Knowledgebase 2024. Nucleic Acids Res. 2024;52(D1):D672–8. doi:10.1093/nar/gkad1025 PubMed PMID: 37941124; PubMed Central PMCID: PMC10767911.

32. Guo X, Lin M, Rockowitz S, Lachman HM, Zheng D. Characterization of human pseudogene-derived non-coding RNAs for functional potential. PloS One. 2014;9(4):e93972. doi:10.1371/journal.pone.0093972 PubMed PMID: 24699680; PubMed Central PMCID: PMC3974860.

33. Koven A, He X, Zhang T, Huang S, Farcas M, Hysi E, et al. Noninvasive photoacoustic imaging maps collagen and muscle remodelling in bladder outlet obstruction. BJU Int. 2026;138(6):1123–32. doi:10.1111/bju.70444 PubMed PMID: 42802299.

34. Chen J, Peng L, Chen G, Chen Y, Zeng X, Zhang J, et al. Single-cell transcriptomics reveal the remodeling landscape of bladder in patients with obstruction-induced detrusor underactivity. MedComm. 2024;5(3):e490. doi:10.1002/mco2.490 PubMed PMID: 38414668; PubMed Central PMCID: PMC10896249.

35. Luo Y, Fan R. Deconvolution analysis of cell-type expression from bulk tissues by integrating with single-cell expression reference. Genet Epidemiol. 2022;46(8):615–28. doi:10.1002/gepi.22494 PubMed PMID: 35788983; PubMed Central PMCID: PMC9669104.

